# Analytical and Clinical Validation of HNKlear, a Saliva Liquid Biopsy Assay for Head and Neck Squamous Cell Carcinoma, with Exploratory Clinical Applications

**DOI:** 10.64898/2026.12.03.26369610

**Authors:** Yue Qiu, Ling Lu, Amanda Halevan, Andrew Y. Lu, Avery K. Allen, Yosr Doghri, Sophie P. Gerndt, Dexiang Gao, Carissa Thomas, Brian P. Cervenka, Julie A. Goddard, Neil D. Gross, Sophia Bornstein, John I. Song, Brian L. Harry, Jose P. Zevallos, Shi-Long Lu

## Abstract

**Background:** Rigorous analytical and clinical validation represents a critical bottleneck in translating promising molecular biomarkers into robust and reliable diagnostic assays for clinical use. We previously developed HNKlear, a saliva-based liquid biopsy assay for head and neck squamous cell carcinoma (HNSCC) based on DNA methylation at genomic loci encoding microRNAs. This study aimed to validate HNKlear both analytically and clinically and to explore its potential clinical utility.

**Methods:** Analytical validation included assessments of the limit of detection (LoD), analytical specificity, sample stability under different temperature and storage conditions, precision and reproducibility across runs, instruments, operators, and laboratories, and interference from nine substances potentially present in saliva. Clinical validation was conducted using the previously established and locked algorithm in an independent cohort of 429 participants, comprising 223 patients with HNSCC and 206 demographically matched non-cancer controls. Exploratory analyses evaluated the potential of HNKlear for recurrence risk stratification, post-treatment molecular residual disease (MRD) assessment, and recurrence surveillance.

**Results:** The LoD was 1 ng/mL and 2.5 ng/mL in FaDu and UMSCC47 cell-spiking experiments, respectively. No false-positive results were observed in analytical specificity experiments using the nonmalignant oral epithelial cell line OKF6. HNKlear demonstrated sample stability under the evaluated storage conditions, including temperatures ranging from −20°C to 40°C and storage durations of up to 7 days. Intra-run, inter-run, inter-instrument, inter-operator, and inter-laboratory coefficients of variation (CVs) ranged from 0.03% to 4.29% across seven methylation biomarkers. Interference testing demonstrated generally consistent detection in the presence of nine potential interfering substances, with no false-positive results. In the independent clinical validation cohort, HNKlear achieved a sensitivity of 87.0% and specificity of 95.1% using the locked algorithm. Exploratory analyses demonstrated significant differences in HNKlear measurements between patients with and without subsequent recurrence, suggested its potential for recurrence risk stratification. Post-treatment HNKlear measurements also showed potential for MRD assessment. In longitudinal monitoring, recurrence was documented in 67.9% (19/28) of HNKlear-positive patients, whereas 95.7% (22/23) of HNKlear-negative patients remained without documented recurrence.

**Conclusions:** HNKlear demonstrated robust analytical performance and high diagnostic accuracy in an independent clinical cohort, supporting its potential as a noninvasive saliva-based diagnostic assay for HNSCC. Exploratory findings suggest applications in recurrence risk stratification, MRD assessment and recurrence surveillance, warranting further prospective studies to establish clinical utility.

## INTRODUCTION

Head and neck squamous cell carcinoma (HNSCC) is a heterogeneous group of malignancies arising from the mucosal epithelium of the oral cavity, oropharynx, hypopharynx, and larynx [**1**, **2**]. Despite advances in diagnostics and treatment, HNSCC continues to impose substantial morbidity and mortality [**3**, **4**]. Clinical outcomes are strongly influenced by disease stage at diagnosis, with many patients presenting with locoregionally advanced disease and remaining at risk for recurrence following treatment [**1**, **2**, **5**]. Current diagnostic and surveillance approaches rely primarily on clinical examination, imaging, and tissue biopsy, which may be invasive, resource-intensive, or limited in their ability to detect early or subclinical disease [**6**, **7**]. Furthermore, post-treatment surveillance remains challenging because treatment-related anatomical and inflammatory changes can complicate the identification of recurrent malignancy [**7**, **8**]. These limitations underscore the need for accurate, noninvasive, and readily accessible molecular diagnostic approaches to improve HNSCC detection and complement existing surveillance strategies [**9**].

Liquid biopsy has emerged as a promising strategy for cancer detection and disease monitoring through the analysis of tumor-associated molecular alterations in accessible body fluids [**10–13**]. Although most liquid biopsy approaches have focused on blood-based biomarkers, alternative body fluids may offer distinct advantages for specific cancer types because of their anatomical proximity to the tumor site [**13–15**]. Among these, saliva is particularly attractive for HNSCC because of its proximity to tumors arising in the upper aerodigestive tract, noninvasive collection, and suitability for repeated sampling [**16**]. Saliva contains tumor-associated nucleic acids and other molecular components that may provide clinically relevant information about disease status [**17**, **18**]. Aberrant DNA methylation, an important epigenetic alteration in carcinogenesis [**19**], represents an attractive biomarker class because of its cancer-associated patterns, molecular stability, and compatibility with sensitive quantitative detection methods [**20–22**]. In particular, methylation of genomic loci encoding microRNAs (mgmiRs) has been implicated in HNSCC and may provide discriminatory molecular signatures for saliva-based cancer detection [**23**]. However, despite promising biomarker discovery studies, the translation of saliva-based molecular diagnostics into routine clinical practice remains limited by challenges in analytical robustness, reproducibility, and independent clinical validation [**13**, **15**, **24**].

In our previous study, we identified a panel of seven aberrantly methylated genomic loci encoding microRNAs—miR-9-1, miR-124-1, miR-124-2, miR-124-3, miR-129-2, miR-137, and miR-148a—and developed a quantitative methylation-specific PCR-based assay for HNSCC, subsequently designated HNKlear [**23**]. Although HNKlear distinguished HNSCC from non-cancer controls with high sensitivity and specificity in an internal validation cohort, further analytical and clinical validation and exploration of its potential clinical utility remained necessary to advance HNKlear toward clinical implementation. To address these needs, the present study systematically evaluated the analytical performance of HNKlear, including its limit of detection, analytical specificity, sample stability, precision, reproducibility across instruments, operators, and laboratories, and resistance to potential interfering substances in saliva. Independent clinical validation was conducted in a cohort of 429 participants, comprising 223 patients with HNSCC and 206 demographically matched non-cancer controls, using the previously established and locked algorithm [**23**]. In addition, exploratory analyses assessed the potential applications of HNKlear in recurrence risk stratification, molecular residual disease assessment, and recurrence surveillance.

## MATERIALS AND METHODS

### HNKlear assay

HNKlear is a saliva-based molecular assay that measures DNA methylation of seven genomic loci for microRNA (mgmiRs) using quantitative methylation-specific polymerase chain reaction (qMS-PCR), as previously described [**23**]. Briefly, saliva samples were collected using Oragene DNA collection kits (OG-600; DNA Genotek) and stored at −80°C until processing. Genomic DNA was extracted using the prepIT.L2P DNA extraction Kit (DNA Genotek), followed by bisulfite conversion using the EZ DNA Methylation-Gold Kit (Zymo Research). Methylation levels of the seven mgmiRs were quantified by qMS-PCR using marker-specific primers, with β-actin as an internal reference. Reactions were performed in triplicate, and relative methylation levels were calculated using the 2^−ΔCt method. The previously established HNKlear diagnostic algorithm integrates methylation measurements from the seven mgmiRs to generate a predicted probability of HNSCC [**23**]. The original algorithm and classification cutoff were retained without modification throughout the current clinical validation and clinical utility analyses.

### Analytical Sensitivity and Specificity

Analytical sensitivity was evaluated by determining the limit of detection (LoD) of HNKlear using genomic DNA derived from two HNSCC cell lines, HPV-positive UMSCC47 and HPV-negative FaDu. Saliva samples collected from 10 individuals without HNSCC were pooled to establish a non-cancer saliva matrix. Genomic DNA was added at eight concentrations (20, 10, 5, 2.5, 1, 0.5, 0.25, and 0.1 ng/mL), with six replicates tested at each concentration. All samples underwent the complete HNKlear analytical workflow, including DNA extraction, methylation analysis, and classification using the previously established algorithm [**23**]. Preliminary LoD for each cell line was defined as the lowest concentrations yielding positive HNKlear results in all six replicates. These concentrations were subsequently evaluated in 20 additional replicates to confirm detection performance. The LoD was considered confirmed when all 20 replicates yielded positive HNKlear classifications. Blank controls were included to monitor background signals and potential contamination.

Analytical specificity was assessed using genomic DNA from the nonmalignant oral epithelial cell line OKF6, spiked into pooled non-HNSCC saliva before DNA extraction at the same eight concentrations, with six replicates per concentration. Samples were processed using the complete HNKlear analytical workflow as detailed above including blank controls.

### Stability Assessment of the HNKlear Assay

To evaluate the stability of the HNKlear assay under different storage conditions, saliva samples from individuals without HNSCC were collected using Oragene DNA collection kits (OG-600; DNA Genotek). Genomic DNA extracted from UMSCC47 or FaDu cell lines was spiked into HNSCC-negative saliva samples at concentrations corresponding to 1×, 5×, and 10× the LoDs. The spiked saliva samples were stored at four different temperatures (40°C, room temperature [RT], 4°C, and −20°C) for up to 7 days. Samples were evaluated on days 0, 1, 3, and 7 using the HNKlear assay, with six replicates tested for each cell line, DNA concentration, storage temperature, and time point. Day 0 samples were tested at RT to establish baseline detection. Assay stability was assessed based on the proportion of replicates yielding positive detection under each storage condition and time point.

### Precision and Reproducibility

Precision and reproducibility of mgmiR expression measurements in HNKlear were evaluated using UMSCC47 and FaDu cells. Intra-run precision (repeatability) was assessed using three replicate measurements performed on the same plate under identical experimental conditions. Inter-run precision was evaluated using three independent measurements performed on different days over a 10-day period by the same operator. Reproducibility was further assessed across different qPCR instruments, operators, and laboratories, with three independent measurements performed under each condition. Precision and reproducibility were quantified using the coefficient of variation (CV), calculated as (standard deviation/mean) × 100 from mgmiR expression levels.

### Evaluation of Potential Interfering Substances

The effects of nine potential interfering substances on HNKlear performance were evaluated in saliva samples following the general principles of interference testing described in the Clinical and Laboratory Standards Institute guideline EP07 (*Interference Testing in Clinical Chemistry*, 3rd edition, 2018). Potential interfering substances were tested at the concentrations specified in Table 4. Each substance was added to saliva samples from individuals without HNSCC, with or without the addition of HNSCC-derived genomic DNA at three times the limit of detection (3× LoD), to generate positive and negative samples, respectively. The 3× LoD concentration was selected based on the analytical interference testing approach used for an FDA-cleared saliva-based molecular diagnostic assay (FDA 510(k) K202755). Eight replicates were tested under each condition using HNKlear, and the number of positive results was recorded to assess potential interference with detection.

### Patient Enrollment and Sample Collection

Two clinical cohorts were included for independent clinical validation of HNKlear and exploratory assessment of its potential clinical utility. Patient enrollment, informed consent, and sample collection were conducted under protocols approved by the Institutional Review Boards of the participating institutions. Samples were de-identified and coded before HNKlear testing. Demographic, clinicopathological, and longitudinal clinical data were collected and managed using Research Electronic Data Capture (REDCap).

### Independent External Clinical Validation

The external validation cohort comprised 429 participants recruited at Washington University in St. Louis, including 223 treatment-naïve patients with HNSCC and 206 non-cancer controls. Investigators performing HNKlear testing were blinded to case or control status. The previously established algorithm and diagnostic cutoff were locked before external validation and applied without modification. Diagnostic performance was evaluated by calculating sensitivity and specificity and performing receiver operating characteristic curve analysis. Sensitivity was further assessed according to primary tumor site.

### Exploratory Assessment of Clinical Utility

A total of 151 patients with HNSCC were enrolled in a prospective longitudinal observational study at the University of Colorado Anschutz Medical Campus. Serial saliva samples were collected before treatment, after treatment, and during subsequent follow-up, with 1–16 follow-up samples collected per patient. Primary tumor tissue samples were also collected at the time of surgery from a subset of patients. Patients underwent standard-of-care clinical evaluations, including physical examination, imaging, and biopsy when clinically indicated. HNKlear testing was performed for research purposes and did not influence clinical management decisions. The previously established and locked algorithm and cutoff were applied without modification in all exploratory analyses.

#### Recurrence Risk Stratification

Pretreatment saliva samples from 38 patients with HNSCC and primary tumor tissues from 58 patients were analyzed separately. Patients were stratified into low- and high-risk groups based on HNKlear-derived predicted probabilities using the prespecified diagnostic cutoff. Recurrence-free survival (RFS) was defined as the time from treatment to the first documented disease recurrence. Patients without an event were censored at their last available follow-up. RFS was estimated using the Kaplan–Meier method, and differences between risk groups were assessed using the log-rank test.

#### Postoperative Molecular Residual Disease Assessment

Paired preoperative and postoperative saliva samples from 42 patients with HNSCC were analyzed. Postoperative samples were collected within three months after surgery. Preoperative and postoperative DNA methylation levels were compared using the Wilcoxon signed-rank test. The association between postoperative HNKlear status and subsequent disease recurrence was assessed using Fisher’s exact test.

#### Longitudinal Surveillance for Disease Recurrence

Serial saliva samples from 51 patients with HNSCC collected during post-treatment surveillance were analyzed. At the patient level, HNKlear positivity was defined as at least one positive saliva sample during longitudinal follow-up, whereas HNKlear negativity required all available follow-up samples to be negative. Longitudinal HNKlear results were compared with documented clinical recurrence status, including the timing of HNKlear positivity relative to clinical recurrence diagnosis. Patients without documented recurrence were followed through their last available clinical assessment.

## RESULTS

### Analytical Sensitivity and Specificity of HNKlear

In the initial LoD study, HNKlear consistently detected UMSCC47-derived genomic DNA at concentrations of 2.5 ng/mL and above and FaDu-derived genomic DNA at concentrations of 1 ng/mL and above, with all six replicates testing positive at each concentration (Table 1). Detection rates decreased progressively at lower concentrations, reaching 0/6 replicates at 0.1 ng/mL for both cell lines. In the confirmatory LoD study, all 20 replicates tested positive at the respective concentrations, establishing LoDs of 2.5 ng/mL for UMSCC47 and 1 ng/mL for FaDu. No detectable signals were observed in blank control wells.

**Table 1.** Analytical sensitivity (limit of detection) and specificity of HNKlear.

| **Cell line** | **Spiked genomic DNA (ng/mL)** |  |  |  |  |  |  |  |
|  | **20** | **10** | **5** | **2.5** | **1** | **0.5** | **0.25** | **0.1** |
|---|---|---|---|---|---|---|---|---|
| UMSCC47 (HPV+) | 6/6 | 6/6 | 6/6 | **6/6<br>(20/20)** | 4/6 | 3/6 | 2/6 | 0/6 |
| FaDu (HPV−) | 6/6 | 6/6 | 6/6 | 6/6 | **6/6<br>(20/20)** | 5/6 | 3/6 | 0/6 |
| OKF6 (nonmalignant) | 0/6 | 0/6 | 0/6 | 0/6 | 0/6 | 0/6 | 0/6 | 0/6 |

Values represent the number of HNKlear-positive replicates relative to the total number tested. Bold values indicate results at the established limits of detection (LoDs). Values in parentheses represent results from 20 additional replicates tested for LoD confirmation.

In the analytical specificity study, all 48 replicates containing OKF6-derived genomic DNA across eight concentrations (0.1–20 ng/mL) tested negative for HNKlear (Table 1), indicating no false-positive classifications under the evaluated experimental conditions.

### Stability of the HNKlear Assay Under Different Storage Conditions

At 1× LoD, HNKlear maintained detection rates ranging from 4/6 to 6/6 replicates across all evaluated storage temperatures (−20°C to 40°C) throughout the 7-day period. At 5× and 10× LoD, all six replicates tested positive under all evaluated storage conditions and time points, except for one missed detection at 5× LoD for FaDu on day 3 at −20°C (Table 2). These findings support the stability of HNKlear detection in preserved saliva for up to 7 days across the evaluated storage temperatures.

**Table 2.**
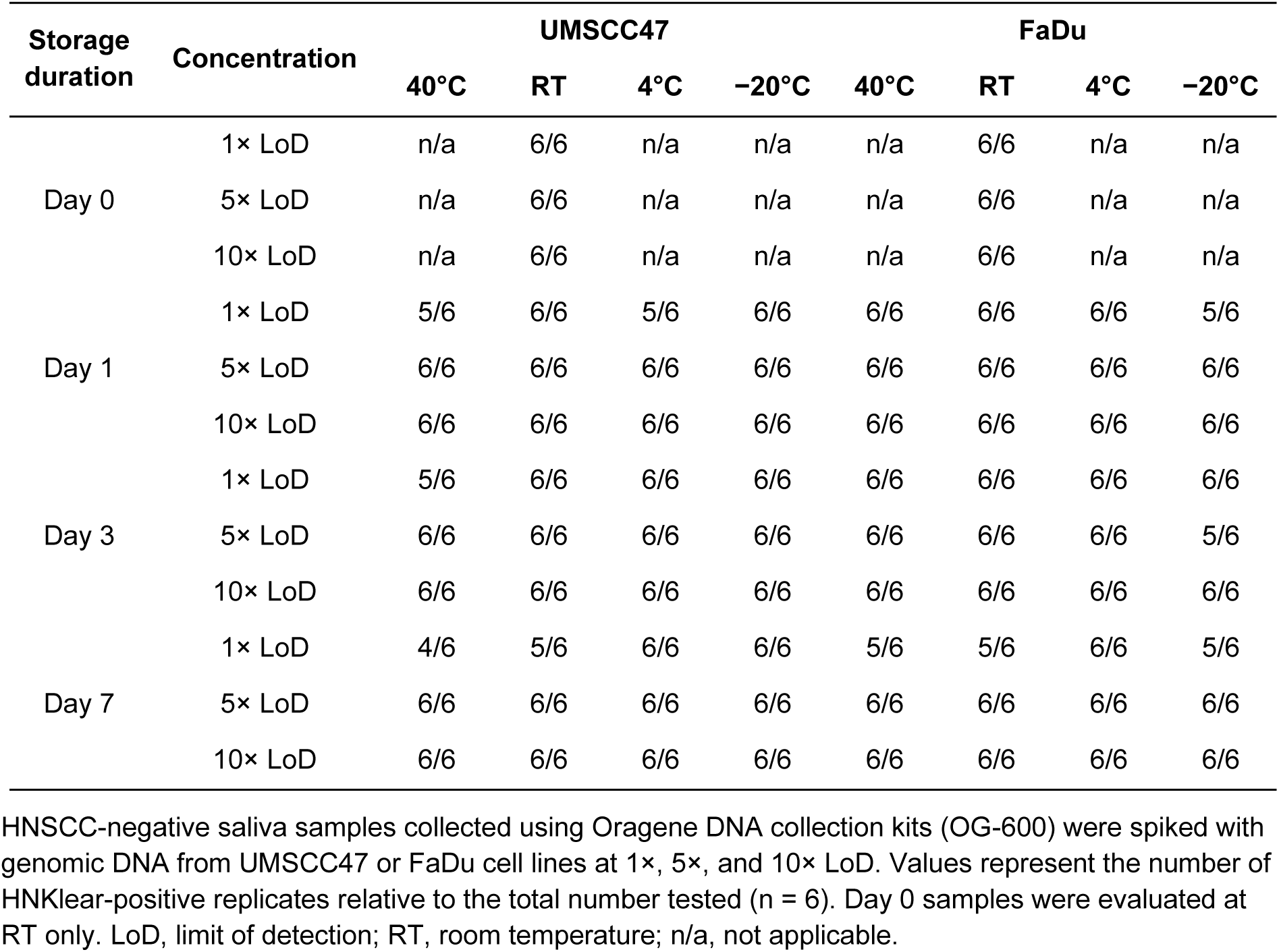
Stability of HNKlear detection in saliva under different storage conditions.

| **Storage duration** | **Concentration** | **UMSCC47** |  |  |  | **FaDu** |  |  |  |
|  |  | **40°C** | **RT** | **4°C** | **−20°C** | **40°C** | **RT** | **4°C** | **−20°C** |
|---|---|---|---|---|---|---|---|---|---|
| Day 0 | 1× LoD | n/a | 6/6 | n/a | n/a | n/a | 6/6 | n/a | n/a |
|  | 5× LoD | n/a | 6/6 | n/a | n/a | n/a | 6/6 | n/a | n/a |
|  | 10× LoD | n/a | 6/6 | n/a | n/a | n/a | 6/6 | n/a | n/a |
| Day 1 | 1× LoD | 5/6 | 6/6 | 5/6 | 6/6 | 6/6 | 6/6 | 6/6 | 5/6 |
|  | 5× LoD | 6/6 | 6/6 | 6/6 | 6/6 | 6/6 | 6/6 | 6/6 | 6/6 |
|  | 10× LoD | 6/6 | 6/6 | 6/6 | 6/6 | 6/6 | 6/6 | 6/6 | 6/6 |
| Day 3 | 1× LoD | 5/6 | 6/6 | 6/6 | 6/6 | 6/6 | 6/6 | 6/6 | 6/6 |
|  | 5× LoD | 6/6 | 6/6 | 6/6 | 6/6 | 6/6 | 6/6 | 6/6 | 5/6 |
|  | 10× LoD | 6/6 | 6/6 | 6/6 | 6/6 | 6/6 | 6/6 | 6/6 | 6/6 |
| Day 7 | 1× LoD | 4/6 | 5/6 | 6/6 | 6/6 | 5/6 | 5/6 | 6/6 | 5/6 |
|  | 5× LoD | 6/6 | 6/6 | 6/6 | 6/6 | 6/6 | 6/6 | 6/6 | 6/6 |
|  | 10× LoD | 6/6 | 6/6 | 6/6 | 6/6 | 6/6 | 6/6 | 6/6 | 6/6 |

HNSCC-negative saliva samples collected using Oragene DNA collection kits (OG-600) were spiked with genomic DNA from UMSCC47 or FaDu cell lines at 1×, 5×, and 10× LoD. Values represent the number of HNKlear-positive replicates relative to the total number tested (n = 6). Day 0 samples were evaluated at RT only. LoD, limit of detection; RT, room temperature; n/a, not applicable.

### Precision and Reproducibility

HNKlear demonstrated low variability in mgmiR methylation measurements across all evaluated experimental conditions (Table 3). Intra-run CVs ranged from 0.26% to 2.86%, while inter-run CVs ranged from 0.03% to 2.44%. Inter-instrument, inter-operator, and inter-laboratory CVs ranged from 0.07% to 2.59%, 0.15% to 3.84%, and 0.72% to 4.29%, respectively. All seven mgmiRs exhibited CVs below 5% across both cell lines and all evaluated conditions, demonstrating high analytical precision and reproducibility of HNKlear.

**Table 3.** Precision and reproducibility of mgmiR methylation measurements in HNKlear.

| **Marker** | **Cell line** | **Coefficient of variation (CV, %)** |  |  |  |  |
|  |  | **Intra-run** | **Inter-run** | **Inter-instrument** | **Inter-operator** | **Inter-laboratory** |
|---|---|---|---|---|---|---|
| 124-1 | UMSCC47 | 0.34 | 0.76 | 0.55 | 1.60 | 2.31 |
|  | FaDu | 0.86 | 0.63 | 1.97 | 1.43 | 3.67 |
| 124-2 | UMSCC47 | 1.57 | 0.76 | 0.33 | 1.51 | 1.89 |
|  | FaDu | 0.88 | 2.18 | 0.32 | 3.84 | 2.92 |
| 124-3 | UMSCC47 | 0.29 | 0.33 | 1.78 | 0.30 | 0.89 |
|  | FaDu | 0.93 | 0.30 | 1.17 | 0.30 | 1.42 |
| 129-2 | UMSCC47 | 2.86 | 2.44 | 0.42 | 2.44 | 4.29 |
|  | FaDu | 0.54 | 1.89 | 2.59 | 1.89 | 2.30 |
| 137 | UMSCC47 | 0.26 | 0.03 | 2.35 | 0.15 | 0.78 |
|  | FaDu | 1.39 | 0.49 | 1.86 | 2.49 | 2.92 |
| 148a | UMSCC47 | 1.15 | 0.29 | 0.07 | 0.29 | 1.47 |
|  | FaDu | 2.55 | 0.98 | 1.94 | 0.98 | 0.72 |
| 9-1 | UMSCC47 | 0.67 | 0.15 | 1.42 | 1.04 | 1.30 |
|  | FaDu | 0.84 | 0.66 | 1.08 | 1.58 | 3.33 |

Values are expressed as coefficients of variation (CV, %), calculated as (standard deviation/mean) × 100 using mgmiR methylation levels. Three independent measurements were performed under each experimental condition. Intra-run precision was assessed on the same plate under identical conditions, and inter-run precision was evaluated across different days over a 10-day period using the same operator. Reproducibility was further assessed across different qPCR instruments, operators, and laboratories.

### Evaluation of Potential Interfering Substances

The effects of nine potential interfering substances on HNKlear performance were evaluated in saliva samples (Table 4). All eight positive samples were correctly identified in the presence of six substances, including mucin, nicotine, nasal spray, cough drops, sore throat spray, and white blood cells. Positive detection rates were 87.5% (7/8) in the presence of nasal rinse and toothpaste and 75% (6/8) in the presence of mouthwash. All negative samples remained negative across the nine substances tested. These findings demonstrate consistent detection in the presence of most substances evaluated, with occasional missed detections observed for nasal rinse, toothpaste, and mouthwash.

**Table 4.** Effects of potential interfering substances in saliva on HNKlear performance.

| **Potential interfering substance** | **Concentration** | **Positive samples<br>(3× LoD)** | **Negative samples** |
|---|---|---|---|
| Mucin | 2.5 mg/mL | 8/8 | 0/8 |
| Nicotine | 0.03 mg/mL | 8/8 | 0/8 |
| Nasal spray (Afrin®) | 15% v/v | 8/8 | 0/8 |
| Cough drop (Cepacol®) | 3 mg/mL | 8/8 | 0/8 |
| Sore throat spray (Chloraseptic®) | 5% v/v | 8/8 | 0/8 |
| Nasal rinse (NeilMed®) | 1.25% v/v | 7/8 | 0/8 |
| White blood cells | 1 × 10<sup>6</sup> cells/mL | 8/8 | 0/8 |
| Toothpaste (Colgate®) | 0.5% v/v | 7/8 | 0/8 |
| Mouthwash (Crest®) | 5% v/v | 6/8 | 0/8 |

Values represent the number of HNKlear-positive replicates relative to the total number tested. LoD, limit of detection.

### Independent External Clinical Validation

The demographic and clinical characteristics of the external validation cohort are summarized in Table 5. Using the previously established and locked algorithm, HNKlear achieved an overall sensitivity of 87.0% (194/223) and a specificity of 95.1% (196/206). Sensitivity was 83.3% (60/72) for oral cavity squamous cell carcinoma (OSCC), 88.0% (110/125) for oropharyngeal squamous cell carcinoma (OPSCC), and 92.3% (24/26) for laryngeal squamous cell carcinoma (LSCC). HNKlear demonstrated comparable sensitivity across clinicopathological subgroups, including early (stage I–II) and advanced (stage III–IV) disease (85.3% and 90.0%, respectively), T1 and T2–T4 tumors (84.9% and 88.1%, respectively), and node-negative (N0) and node-positive (N1– N3) disease (86.8% and 87.3%, respectively). These findings demonstrate that HNKlear maintained high diagnostic performance in an independent external cohort, with comparable sensitivity across anatomical subsites and clinical stages, including early-stage disease.

**Table 5.** Patient characteristics and HNKlear diagnostic performance in the independent external validation cohort. carcinoma; NA, not available.

| **A. Demographic and clinicopathological characteristics** |  |  |  |  |  |
| **Characteristic** | **Controls<br>(n = 206)** | **All HNSCC<br>(n = 223)** | **OSCC<br>(n = 72)** | **OPSCC<br>(n = 125)** | **LSCC<br>(n = 26)** |
|---|---|---|---|---|---|
| Age, years (mean ± SD) | 59.8 ± 9.2 | 62.0 ± 9.5 | 63.7 ± 9.7 | 60.6 ± 9.1 | 64.3 ± 9.8 |
| **Sex, n (%)** |  |  |  |  |  |
| Male | 128 (62.1) | 182 (81.6) | 47 (65.3) | 114 (91.2) | 21 (80.8) |
| Female | 78 (37.9) | 41 (18.4) | 25 (34.7) | 11 (8.8) | 5 (19.2) |
| **Smoking status, n (%)** |  |  |  |  |  |
| Never | 60 (29.3) | 59 (26.7) | 24 (33.3) | 35 (28.5) | 0 (0.0) |
| Current | 51 (24.9) | 66 (29.9) | 27 (37.5) | 28 (22.8) | 11 (42.3) |
| Former | 94 (45.9) | 96 (43.4) | 21 (29.2) | 60 (48.8) | 15 (57.7) |
| p16-positive, n/N (%) | — | — | 1/11 (9.1) | 109/125 (87.2) | NA |
| **T category, n (%)** |  |  |  |  |  |
| T1 | — | 60 (26.9) | 12 (16.7) | 43 (34.4) | 5 (19.2) |
| T2 | — | 80 (35.9) | 22 (30.6) | 52 (41.6) | 6 (23.1) |
| T3 | — | 38 (17.0) | 15 (20.8) | 18 (14.4) | 5 (19.2) |
| T4 | — | 45 (20.2) | 23 (31.9) | 12 (9.6) | 10 (38.5) |
| **N category, n (%)** |  |  |  |  |  |
| N0 | — | 74 (33.2) | 45 (62.5) | 14 (11.2) | 15 (57.7) |
| N1 | — | 88 (39.5) | 9 (12.5) | 75 (60.0) | 4 (15.4) |
| N2 | — | 59 (26.5) | 18 (25.0) | 35 (28.0) | 6 (23.1) |
| N3 | — | 2 (0.9) | 0 (0.0) | 1 (0.8) | 1 (3.8) |
| **Overall stage, n (%)** |  |  |  |  |  |
| I | — | 81 (36.3) | 12 (16.7) | 65 (52.0) | 4 (15.4) |
| II | — | 53 (23.8) | 15 (20.8) | 33 (26.4) | 5 (19.2) |
| III | — | 35 (15.7) | 13 (18.1) | 16 (12.8) | 6 (23.1) |
| IV | — | 54 (24.2) | 32 (44.4) | 11 (8.8) | 11 (42.3) |
| **B. Overall and anatomical subsite-specific diagnostic performance** |  |  |  |  |  |
| **Characteristic** | **Controls<br>(n = 206)** | **All HNSCC<br>(n = 223)** | **OSCC<br>(n = 72)** | **OPSCC<br>(n = 125)** | **LSCC<br>(n = 26)** |
| Sensitivity, % (n/N) | — | 87.0 (194/223) | 83.3 (60/72) | 88.0 (110/125) | 92.3 (24/26) |
| Specificity, % (n/N) | 95.1 (196/206) | — | — | — | — |
| **C. Sensitivity by clinicopathological subgroup** |  |  |  |  |  |
| **Characteristic** | **Subgroup** | **Sensitivity (%)** | **95% CI** |  |  |
| T category | T1 | 84.9 | 72.4–93.3 |  |  |
|  | T2–T4 | 88.1 | 81.1–93.2 |  |  |
| Nodal status | N0 | 86.8 | 74.7–94.5 |  |  |
|  | N1–N3 | 87.3 | 80.2–92.6 |  |  |
| Overall stage | Early (I–II) | 85.3 | 77.3–91.4 |  |  |
|  | Advanced (III–IV) | 90.0 | 80.5–95.9 |  |  |

Values are presented as mean ± standard deviation (SD), number (percentage), or sensitivity with 95% confidence interval (CI), as indicated. Percentages for variables with missing data were calculated using available observations. HNSCC, head and neck squamous cell carcinoma; OSCC, oral cavity squamous cell carcinoma; OPSCC, oropharyngeal squamous cell carcinoma; LSCC, laryngeal squamous cell carcinoma; NA, not available.

### Exploratory Assessment of Clinical Utility

#### Recurrence risk stratification

To investigate the potential of HNKlear for recurrence risk stratification, pretreatment saliva samples from 38 patients and primary tumor tissues from 58 patients were analyzed separately. Kaplan–Meier analysis demonstrated significant differences in RFS between the HNKlear-defined low- and high-risk groups in both primary tumor tissues (p < 0.0001) and pretreatment saliva (p = 0.012) (Fig. 1). These findings suggest the potential of HNKlear for recurrence risk stratification using either tumor tissues or noninvasively collected saliva samples.

**Fig. 1.**
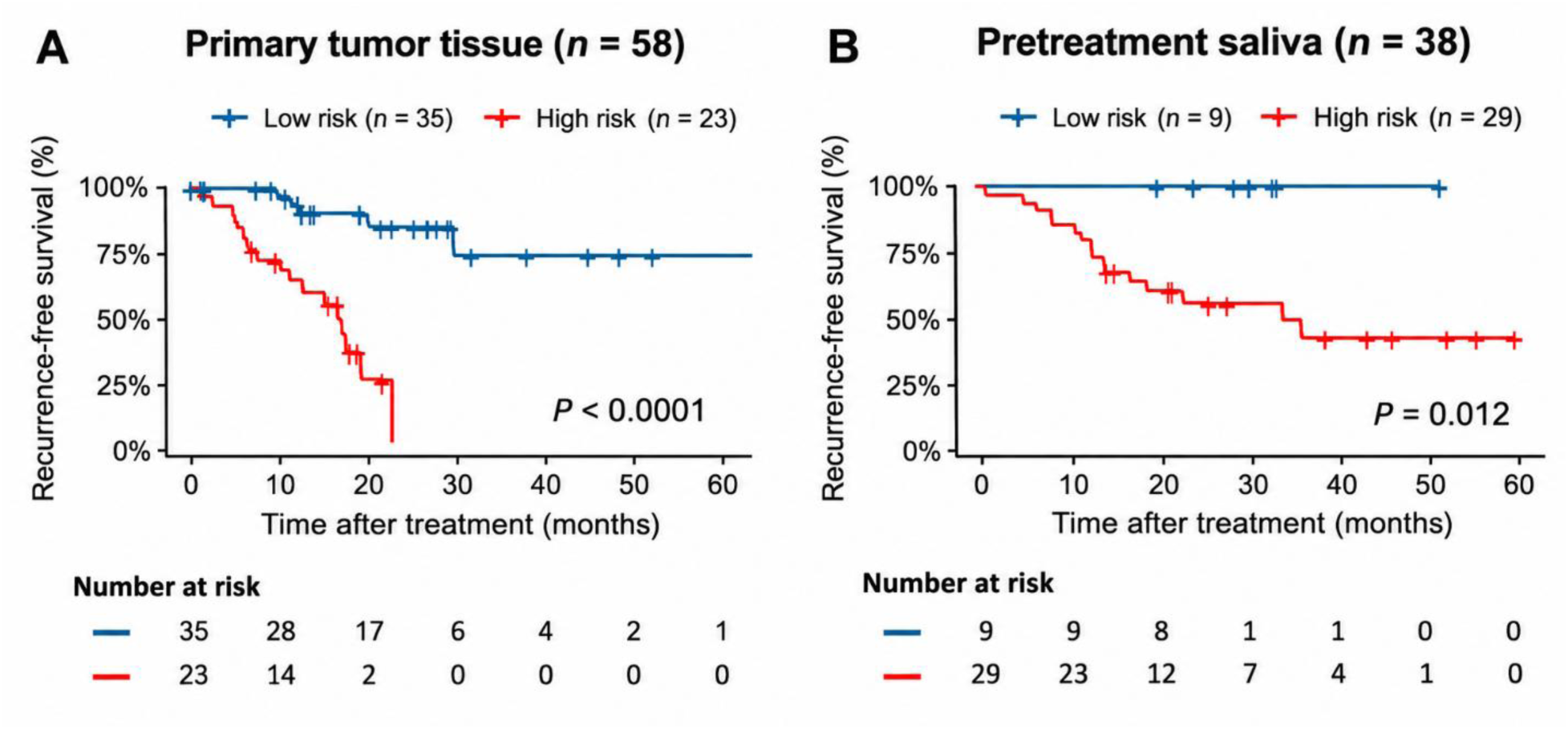
Recurrence risk stratification using HNKlear in primary tumor tissues and pretreatment saliva. Kaplan–Meier curves showing recurrence-free survival in patients with HNSCC stratified into low-risk (blue) and high-risk (red) groups using HNKlear-derived predicted probabilities. Differences between risk groups were assessed using the log-rank test. Tick marks indicate censored observations. Numbers at risk are displayed below each plot.

#### Postoperative Molecular Residual Disease Assessment

To investigate whether HNKlear could detect molecular changes following surgical treatment and identify patients with potential MRD, paired preoperative and postoperative saliva samples from 42 patients with HNSCC were analyzed. HNKlear methylation levels decreased significantly following surgery (*p* = 0.0001; Fig. 2). Among these patients, 34 had negative postoperative HNKlear results, whereas eight tested positive. Recurrence occurred in 62.5% (5/8) of patients with positive postoperative results, compared with 17.6% (6/34) of those with negative results (*p* = 0.00943). These findings demonstrate an association between postoperative HNKlear positivity and recurrence, supporting further investigation of HNKlear as a noninvasive tool for postoperative surveillance and MRD assessment.

**Fig. 2.**
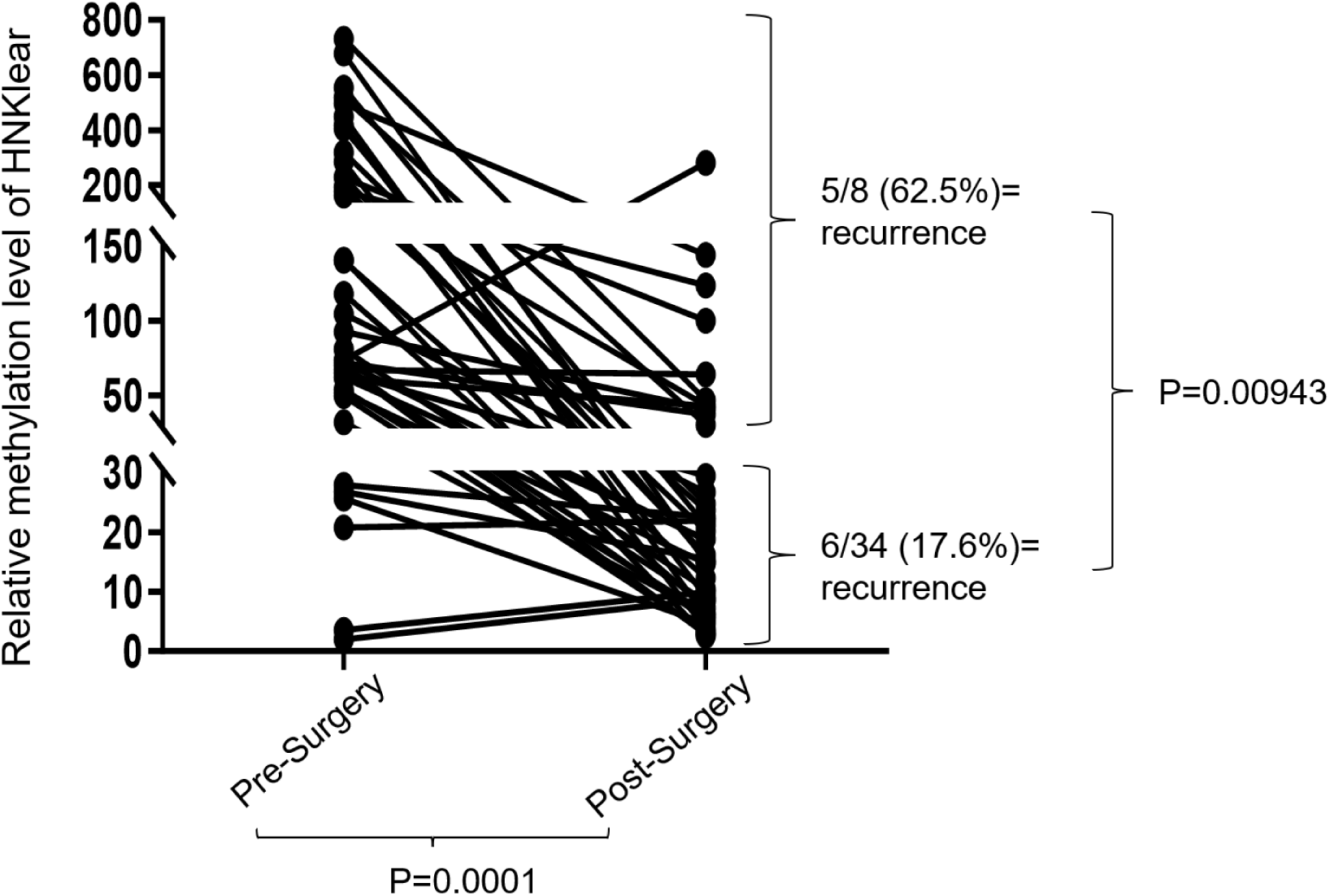
Postoperative changes in HNKlear methylation levels and their association with disease recurrence. Paired preoperative and postoperative saliva samples from 42 patients with HNSCC were analyzed using HNKlear. Postoperative samples were collected within three months after surgery. Lines connect paired measurements from individual patients. Differences between preoperative and postoperative methylation levels were assessed using the Wilcoxon signed-rank test.

#### Longitudinal Surveillance for Disease Recurrence

To investigate the potential of HNKlear for recurrence surveillance, serial saliva samples from 51 patients with HNSCC were analyzed during post-treatment follow-up. At least one positive HNKlear result was observed in 28 patients, of whom 19 (67.9%) developed documented disease recurrence, with HNKlear positivity detected before or at the time of clinical recurrence diagnosis. The remaining nine patients had no documented recurrence at the time of analysis and continued under follow-up. Among 23 patients with consistently negative post-treatment HNKlear results, 22 (95.7%) remained without documented recurrence, whereas one developed recurrence (Fig. 3A).

**Fig. 3.**
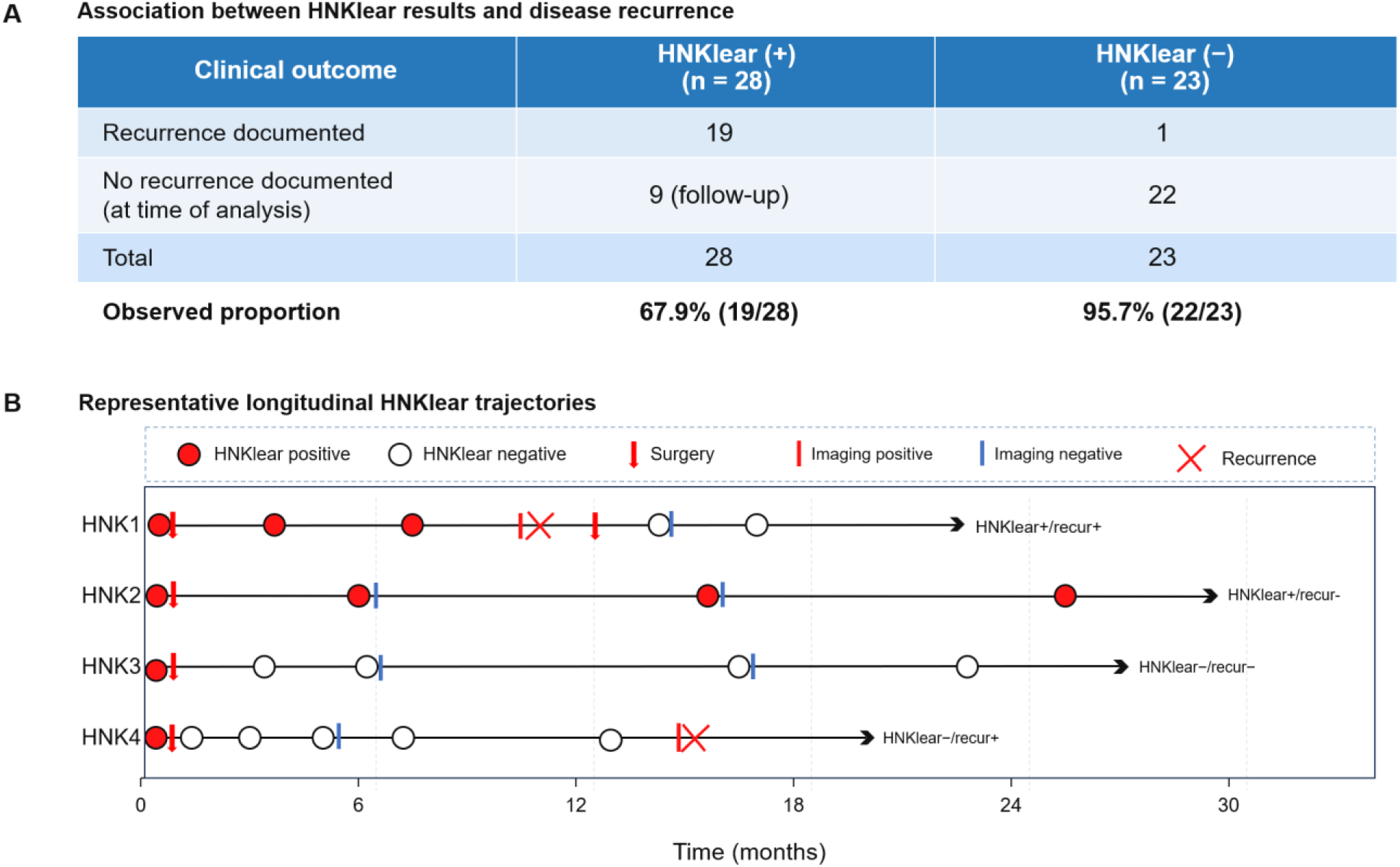
Longitudinal HNKlear results and their association with disease recurrence. (A) Association between HNKlear status and documented disease recurrence in 51 patients. Patients were classified as HNKlear-positive if at least one follow-up saliva sample tested positive and HNKlear-negative if all follow-up samples tested negative. (B) Representative longitudinal HNKlear trajectories in relation to surgical treatment, imaging findings, and disease recurrence, illustrating four clinical scenarios: HNKlear-positive with recurrence (HNK1), HNKlear-positive without documented recurrence (HNK2), HNKlear-negative without documented recurrence (HNK3), and HNKlear-negative with recurrence (HNK4). Red and white circles indicate positive and negative HNKlear results, respectively. Red arrows indicate surgery, red and blue vertical bars indicate positive and negative imaging findings, respectively, and red crosses indicate documented recurrence.

Representative longitudinal HNKlear trajectories in relation to surgical treatment, imaging findings, and disease recurrence are illustrated in Fig. 3B. In HNK1, postoperative HNKlear positivity preceded imaging-confirmed recurrence and converted to negativity following subsequent surgery. HNK2 exhibited persistent HNKlear positivity despite negative imaging and no documented recurrence to date. In HNK3, sustained HNKlear negativity following surgery was consistent with negative imaging and the absence of documented recurrence. In contrast, HNK4 developed disease recurrence despite consistently negative postoperative HNKlear results. These representative trajectories illustrate both the concordance and discordance between HNKlear results and standard-of-care clinical assessments, suggesting that serial HNKlear testing may provide complementary information for recurrence surveillance.

## DISCUSSION

Early detection and effective post-treatment surveillance remain major clinical challenges in the management of HNSCC [**1**, **25**]. Current diagnostic and surveillance approaches rely primarily on clinical examination, imaging, and tissue biopsy, which have limitations in detecting early or subclinical disease and may involve invasive procedures, substantial costs, or repeated imaging [**7**, **9**]. There is therefore a substantial unmet need for reliable, noninvasive molecular tools that can facilitate cancer detection and complement standard-of-care surveillance [**2**, **9**, **26**]. In this study, we conducted comprehensive analytical and independent clinical validation of HNKlear, a saliva-based molecular assay for HNSCC detection. HNKlear demonstrated robust analytical performance and maintained high sensitivity and specificity in an independent, blinded external validation cohort using the previously established and locked algorithm [**23**]. Furthermore, exploratory analyses suggested potential applications in recurrence risk stratification, MRD assessment, and recurrence surveillance. Together, these findings establish the analytical and clinical validity of HNKlear and provide a foundation for investigating its clinical utility in HNSCC management.

Analytical validation is a critical prerequisite for the clinical translation of molecular diagnostic assays [**27**, **28**], particularly those using saliva, a complex biological matrix that may introduce variability in molecular measurements [**29**, **30**]. In this study, comprehensive analytical validation demonstrated the sensitivity, specificity, precision, and reproducibility of HNKlear under different experimental conditions. HNKlear demonstrated high analytical sensitivity for genomic DNA derived from both HPV-positive and HPV-negative HNSCC cell lines, supporting its ability to detect low concentrations of cancer-associated DNA in saliva. The stability of HNKlear detection in saliva under various storage conditions supports flexibility in sample collection, transportation, and short-term storage. The high precision and reproducibility of mgmiR methylation measurements across runs, instruments, operators, and laboratories support the reliability of HNKlear across different laboratory settings. Such reproducibility is particularly important for qPCR-based molecular diagnostics, for which standardized experimental procedures and rigorous assessment of assay performance are essential to ensure reliable and interpretable results [**31**] Interference testing further demonstrated consistent detection in the presence of most commonly encountered salivary substances, although occasional missed detections were observed with nasal rinse, toothpaste, and mouthwash at 3× LoD. Although these findings do not establish a causal relationship between these substances and reduced detection, they highlight the importance of standardized saliva collection procedures and control of preanalytical variables [**29**, **30**]. Collectively, these findings support the analytical reliability of HNKlear and provide a foundation for its continued clinical development.

Independent external validation is essential for establishing the clinical validity and generalizability of molecular assays, as performance observed in the original development cohort may not be maintained across different patient populations and clinical settings [**32**]. HNKlear achieved high sensitivity and specificity in an independent, blinded external cohort using the previously established and locked algorithm and cutoff. This approach minimized potential bias and avoided overfitting associated with recalibration using the validation cohort [**33**]. Importantly, HNKlear demonstrated consistent sensitivity across major anatomical subsites and clinical stages, including early-stage disease. These findings support the generalizability of HNKlear’s diagnostic performance and its potential as a noninvasive molecular tool for HNSCC detection.

Beyond analytical and clinical validation, an important objective of this study was to explore the potential clinical utility of HNKlear throughout the course of HNSCC management. Liquid biopsy approaches are increasingly being investigated for recurrence risk stratification, MRD assessment, and recurrence surveillance in HNSCC [**13**, **34**, **35**]. Notably, HNKlear-defined risk groups exhibited significantly different RFS in analyses of both primary tumor tissues and pretreatment saliva. The ability to stratify patients according to recurrence risk suggests that the methylation biomarkers incorporated into HNKlear may capture molecular features associated with disease recurrence. Saliva-based recurrence risk stratification may provide a noninvasive approach to identifying patients who could benefit from more intensive clinical surveillance. Further studies are needed to determine whether HNKlear provides additional information beyond established clinicopathological risk factors.

The significant reduction in HNKlear methylation levels following surgery and the higher frequency of recurrence among patients with positive postoperative results support its potential application in MRD assessment. These observations are consistent with emerging evidence supporting liquid biopsy-based assessment of residual disease following curative-intent treatment [**15**, **36**]. Postoperative HNKlear positivity may reflect persistent disease-associated molecular signals that are not readily detectable through conventional clinical assessments. However, the relationship between these signals and residual viable tumor cells requires further investigation. The potential of HNKlear to identify patients with MRD could have implications for postoperative risk assessment, surveillance intensity, and treatment decision-making.

Longitudinal surveillance represents another potential clinical application of HNKlear. The observation that HNKlear positivity preceded or coincided with clinically documented recurrence in most patients is consistent with growing evidence that liquid biopsy-based monitoring may facilitate earlier detection of disease recurrence in HNSCC [**34**, **37**, **38**]. Representative longitudinal trajectories further illustrate the dynamic relationships between HNKlear results, imaging findings, and surgical intervention. HNKlear positivity preceding imaging-confirmed recurrence and subsequent conversion to negativity following surgery suggest its potential to provide complementary information on disease status and treatment response. Conversely, persistent HNKlear positivity despite negative imaging and the occurrence of recurrence despite consistently negative HNKlear results highlight the challenges of interpreting discordant findings. Continued follow-up of HNKlear-positive patients without documented recurrence is necessary to clarify the clinical significance of persistent molecular positivity. These observations emphasize that HNKlear should be considered a potential adjunct rather than a replacement for standard-of-care surveillance, including clinical examination, imaging, and biopsy when indicated [**6**].

As a saliva-based molecular assay, HNKlear offers a noninvasive sampling approach that may facilitate repeated testing with minimal procedural burden. Integrating molecular information with conventional clinical assessments could potentially enable more individualized surveillance strategies and facilitate timely evaluation of patients at increased risk of residual or recurrent disease. Before clinical implementation, however, prospective studies are needed to establish optimal testing intervals, characterize the lead time between HNKlear positivity and clinical recurrence, evaluate time-dependent assay performance, and define appropriate clinical management strategies following positive or discordant results. The potential benefits of molecular surveillance must also be weighed against unnecessary investigations, patient anxiety, and healthcare costs [**39**]. Ultimately, prospective interventional studies will be necessary to determine whether incorporating HNKlear into clinical management improves recurrence detection, informs treatment decisions, and leads to better patient outcomes compared with standard-of-care approaches alone.

Several limitations of this study warrant consideration. Although independent external validation demonstrated favorable diagnostic performance, additional multi-institutional studies involving more diverse patient populations are needed to establish broader generalizability [**32**]. The exploratory recurrence risk stratification and MRD analyses were limited by relatively small sample sizes and variability in postoperative sampling times. The influence of adjuvant treatment and other clinicopathological factors also remains to be determined. Longitudinal surveillance analyses were limited by variable sampling intervals and follow-up durations, incomplete outcome ascertainment, and patient-level classification based on any positive result during surveillance. These factors may influence estimates of recurrence detection performance and limit interpretation of the temporal relationship between molecular positivity and clinical recurrence. Furthermore, because HNKlear results did not influence clinical management in this observational study, the clinical benefit of HNKlear-guided management could not be determined.

Despite these limitations, this study provides comprehensive analytical and independent clinical validation of HNKlear as a saliva-based molecular assay for HNSCC detection, together with preliminary evidence supporting its potential applications in recurrence risk prediction, postoperative disease monitoring, and longitudinal surveillance. Future research should prioritize broader multi-institutional clinical validation, and prospective studies, including interventional studies, to establish the clinical utility of HNKlear in HNSCC management [**27**, **39**].

## Data Availability

All data produced in the present study are available upon reasonable request to the authors

## Acknowledgements

We thank Stan Lapidus for his valuable advice on biomarker development, analytical and clinical validation, clinical utility, and commercialization strategies. We are particularly grateful to all patients and control participants who generously contributed their time and biospecimens to this study.

## ARTICLE INFORMATION

### Author Contributions

All authors made substantial contributions to the conception and design of the study or the acquisition, analysis, or interpretation of the data. LSL, JZ, BH, JS and SB, designed the study; YQ, LL, AH and AL performed mgmiR experiments; AA, YD and SG collected clinical samples; DG performed biostatistical analyses; and CT, BC, JG, JS, NG, SB and JZ obtained informed consent from patients and provided clinical samples. All authors reviewed and approved the final manuscript.

### Data Sharing Statement

Meeting Presentation: The results of this study were presented at the American Head and Neck Society (AHNS) 11^th^ International Conference on Head & Neck Cancer. Montreal, Canada, July 8 to 12, 2023 (oral presentation).

## Abbreviations

HNSCC: Head and neck squamous cell carcinoma
mgmiR: Methylation of genomic loci encoding microRNA
qMS-PCR: Quantitative methylation-specific PCR
miR: microRNA
OSCC: Oral squamous cell carcinoma
OPSCC: Oropharynx SCC
LSCC: Larynx SCC
ROC: Receiver operating curve
PPV: Positive predictive value
NPV: Negative predictive value
AUC: Area under the ROC
HPV: Human papilloma virus

